# Geometric Signatures in Electronic Health Records Reveal Undiagnosed Hypermobile Ehlers-Danlos Syndrome

**DOI:** 10.64898/2026.12.14.26370425

**Authors:** Justin Kauffman, Samuel Gelman, Tielman Van Vleck, Joshua Lampert, Benjamin S. Glicksberg, Girish N. Nadkarni, Amy R. Kontorovich

## Abstract

Prevalence estimates for conditions without a diagnostic test rest on diagnosed counts, which are biased by variable recognition. For hypermobile Ehlers-Danlos syndrome (hEDS), an inherited connective tissue disorder that manifests with musculoskeletal instability, chronic pain and numerous systemic symptoms spread across organ systems and years, published diagnosed prevalences range tenfold. In a probability sample of 275,000 of 1.4 million health-system patients, we modeled hEDS, its mimics and the patient background as distributions over whole-record representations learned without diagnoses, jointly with each affected patient’s probability of diagnosis. Among undiagnosed patients the model flagged, chart review confirmed hEDS in 4 of 10 sampled charts, against 3.7 predicted by the model. Prevalence was 0.38% in the health system (95% credible interval 0.33% to 0.44%) and, combined with published data, 0.37% nationally (0.32% to 0.43%): about 1 in 270 people, or 1.3 million in the United States, of whom 34% are diagnosed. Diagnosed counts thus understate hEDS about threefold. Recognition of hEDS as a relatively common yet substantially underdiagnosed condition has important implications for clinical practice, research investment, and healthcare resource allocation.

## Introduction

Not everyone with a disease is diagnosed, yet prevalence estimates routinely rest on *diagnosed* prevalence, the share of a population with a recorded diagnosis. For many conditions, the gap between diagnosis and actual prevalence has repeatedly proved large^1,2^. A condition that appears rare according to its diagnosed prevalence is often low or absent from a differential diagnosis, perpetuating the perception of rarity. In epidemiologic research, a biomarker or a diagnostic test allows affected individuals to be counted independent of clinical recognition, but its absence precludes accurate estimates of prevalence. Lack of accurate prevalence estimates may lead certain conditions to be classified as rare, which leads to less funding, public attention and healthcare resource allocation.

Hypermobile Ehlers-Danlos syndrome (hEDS) is the most common Ehlers-Danlos (EDS) subtype and potentially the most common heritable disorder of connective tissue^3^, yet it is the only one of the 13 EDS subtypes in the 2017 International Classification without a confirmatory molecular test^4,5^. A recent international recommendation proposes that hEDS and hypermobility spectrum disorder (HSD) be recognized as a single clinical spectrum, to be called HSD^6^; here, hEDS refers to the condition as diagnosed under the 2017 criteria, and our estimate includes HSD that presents like it (Discussion). Its diagnosis is slow: confirmed patients report a mean of 10.4 years to diagnosis and 10.45 alternative diagnoses^7^. Unlike clinically silent diseases, which are often discovered through a single revelatory event, hEDS typically confers a substantial symptom burden: chronic pain, fatigue, joint instability, dysautonomia, and gastrointestinal and/or allergic complaints bring patients to care repeatedly, and each visit is recorded^3^. However, the long diagnostic odysseys experienced by most patients who eventually come to a diagnosis attest to the challenges of assembling evidence for hEDS in our traditional clinical framework.

This is the paradox of hEDS: patients’ electronic health records (EHRs) often contain abundant information pointing to the underlying condition, yet the diagnosis comes late or not at all. Whether hEDS is recognized depends on someone putting that information together. Current clinical practice typically addresses problems individually, assuming a comprehensive assessment of each will naturally reveal connections among them^8^. But when a potential unifying diagnosis is believed to be rare, common symptoms are most often attributed to more common, albeit potentially incorrect, conditions^9^. For example, since hEDS is often cited as affecting 1 in 5,000 people, a textbook figure for all EDS types^10^, clinicians are likely to attribute a single manifestation such as palpitations or bloating to far more common conditions. An accurate diagnosis is therefore often stalled until a patient reaches a clinician who assembles findings across organ systems in one assessment, through a presentation conspicuous enough to prompt referral or a clinician insightful enough to make one. Any single visit is unlikely to produce such an encounter, and a longer medical record does not by itself make one more likely. The belief that hEDS is rare lowers this chance further because clinicians are less likely to consider it and a single presentation must be more striking to prompt referral. Underdiagnosis therefore sustains the perception of rarity that causes it.

We present a framework designed to identify the accumulating pool of undiagnosed patients. Information theory provides both a formal account of underdiagnosis and the properties a model needs to read hEDS from a medical record. In this theory, a noisy channel is anything that carries a message from a sender to a reader imperfectly, so that what arrives is not always what was sent^11^. In hEDS, the message is the patient’s true state, and it reaches the reader of the record through two noisy channels in turn: the clinician, who may not perceive a symptom at all or may attribute it, as with palpitations or bloating, to a commoner cause, and the record, which keeps only what the clinician documents and codes. Theoretical results show that a message spread across many noisy findings can be recovered with an error that vanishes as their number grows, provided the reader weighs the findings together^11,12^. A reader that weighs them one at a time, as in routine clinical practice, is left with an error floor that more findings cannot lower unless one of them is conclusive^13^ (Discussion). To build a reader that weighs the findings together, we learn a graph of each patient’s whole record, linking findings through conditional relational structures, and encode it into a compact representation without using diagnostic labels (Fig. 1a–c). We then model these representations as a mixture of hEDS, its mimics and a patient background class, extending FlowGMM^14^ to learn the mimic class without labels, to model which affected patients get diagnosed so that disease is separated from its recognition, and to weight the sample back to the source population (Fig. 1d, e). We used this framework to estimate the volume of undiagnosed hEDS in a large academic health system, validated its detections by expert chart review, and combined the result with published estimates by Bayesian evidence synthesis to estimate national prevalence (Fig. 1f).

**Figure 1.**
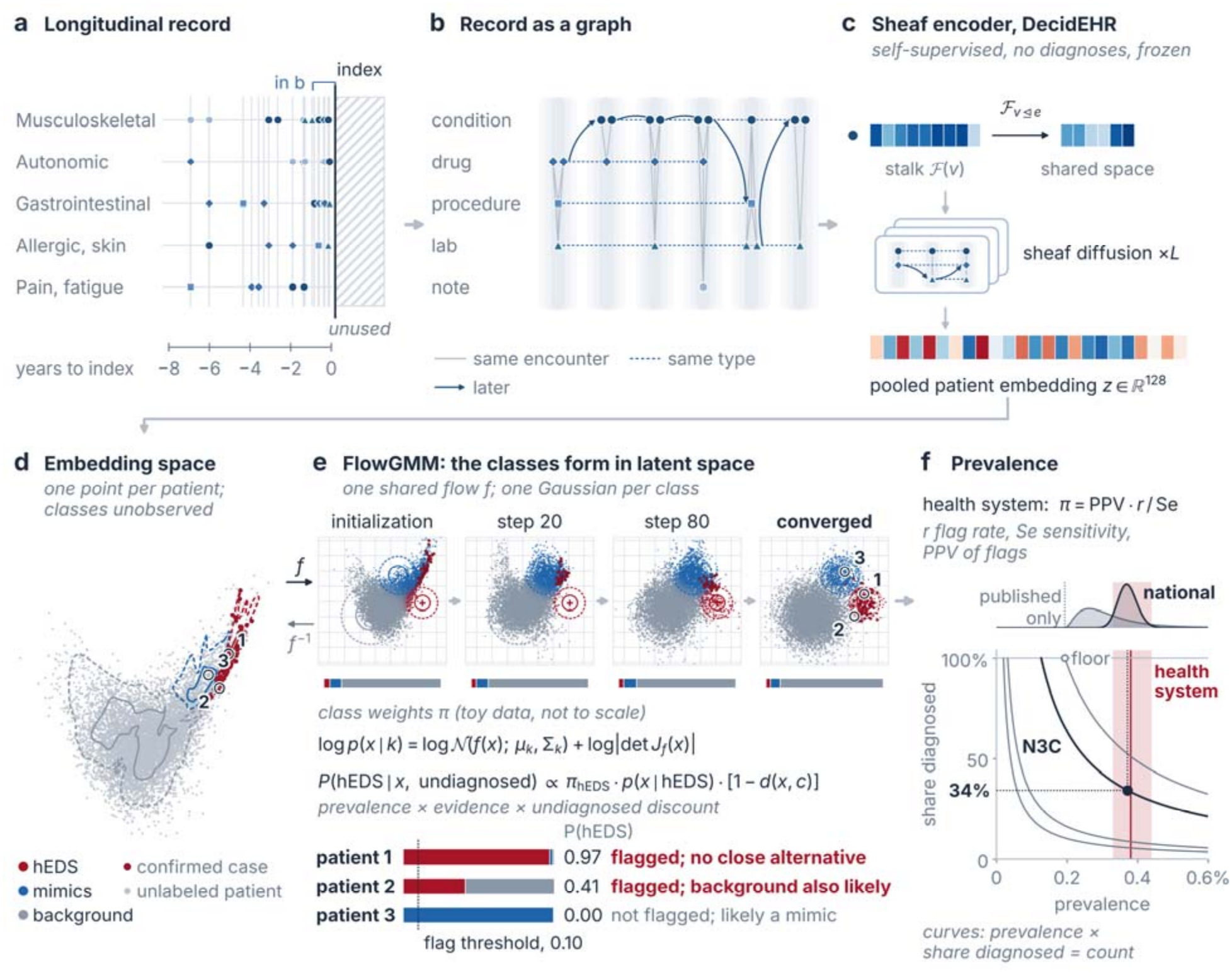
From the longitudinal record to hEDS prevalence. a, Findings of five types (shapes as in b) accrue across organ systems before the index date; later records are not used. b, The last six encounters of a as a typed, time-directed graph. c, The DecidEHR sheaf encoder, self-supervised without diagnoses and frozen. Restriction maps v e carry node stalks (v) into spaces shared along edges, L layers of sheaf diffusion^45,46^ propagate information across the graph, and pooling gives a 128-dimensional embedding z. d, Embedding space, one point per patient; only confirmed cases (red) have a known class. Lines are the class circles of e (1 and 2 s.d.) mapped back through f^−1^. e, FlowGMM^14^: one invertible flow f maps embeddings to a latent space where hEDS (red), mimics (blue) and background (gray) are each Gaussian; snapshots show the classes forming during training. Bars give the class posteriors, as if undiagnosed, of three patients numbered in d and e, against the flag threshold of 0.10. f, In the health system, π = PPV·r/Se. Published diagnosed prevalences (Table 1) fix only prevalence times the share diagnosed (curves; the largest, 0.194%, is a floor); the health-system estimate (band) updates the literature-only distribution (top, gray) to the national posterior (dark), whose median meets the N3C curve at 34% diagnosed. Panels a–c are schematic; d and e show a fit to two-dimensional toy data with hEDS inflated to 3% of points, so class weights are not to scale.

**Table 1.**
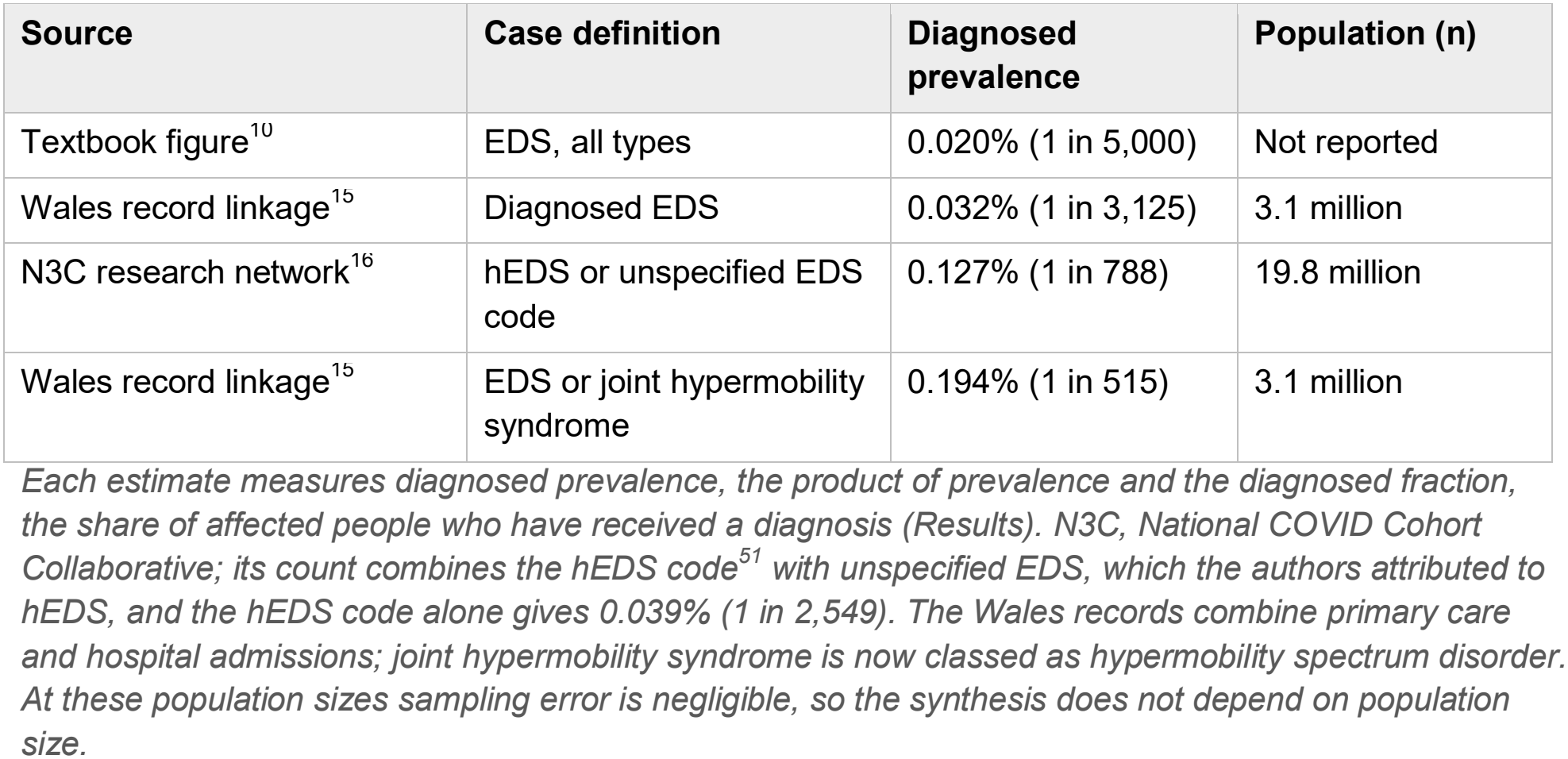
Published estimates of the diagnosed prevalence of hEDS.

## Results

### Published estimates of hEDS prevalence

We first quantified what published evidence alone estimates national hEDS prevalence. Four published estimates were identified (**Table 1**): the traditional textbook figure for EDS (all types) overall (0.020%, 1 in 5,000^10^), a national linkage of primary-care and hospital records in Wales restricted to diagnosed EDS (all types; 0.032%, 1 in 3,125; n = 3.1 million^15^), the prevalence of hEDS or unspecified EDS diagnosis codes in the National COVID Cohort Collaborative (N3C) research network (0.127%, 1 in 788; n = 19.8 million^16^), and the Wales linkage under a broadened case definition adding joint hypermobility syndrome, now classed as hypermobility spectrum disorder (HSD)^4,17^ (0.194%, 1 in 515; n = 3.1 million^15^). Each measure diagnosed prevalence, the product of true prevalence and the fraction of affected individuals who have received a diagnosis; none measures true prevalence. The four figures were combined in a Bayesian synthesis that allows each source its own diagnosed fraction (Methods), and the resulting literature-only distribution served as the prior for all subsequent updating.

Reported diagnosed prevalence varied tenfold across sources, far beyond sampling error at these denominators and consistent with differences in recognition, mode of ascertainment and case definition (all EDS types, hEDS with unspecified EDS, or EDS with joint hypermobility syndrome; Table 1) rather than in disease frequency. Synthesis of the four sources yielded a national prevalence posterior with median 0.30% (95% credible interval 0.22% to 0.57%; Fig. 2a), bounded below by the largest published diagnosed prevalence of 0.194% and only weakly bounded above, because published counts constrain the product of prevalence and recognition but neither factor separately; the implied national diagnosed fraction spanned 22% to 59% (Fig. 2c). This literature-only distribution is the prior that the source-population evidence updates. The literature-only median depended on the diagnosed-fraction prior, ranging from 0.23% to 0.48% as the prior mean diagnosed fraction ranged from 60% to 25%, and fell to 0.21% when the broadened-definition estimate was excluded; the national estimate, dominated by the source-population evidence, ranged only from 0.36% to 0.38% across these analyses.

**Figure 2.**
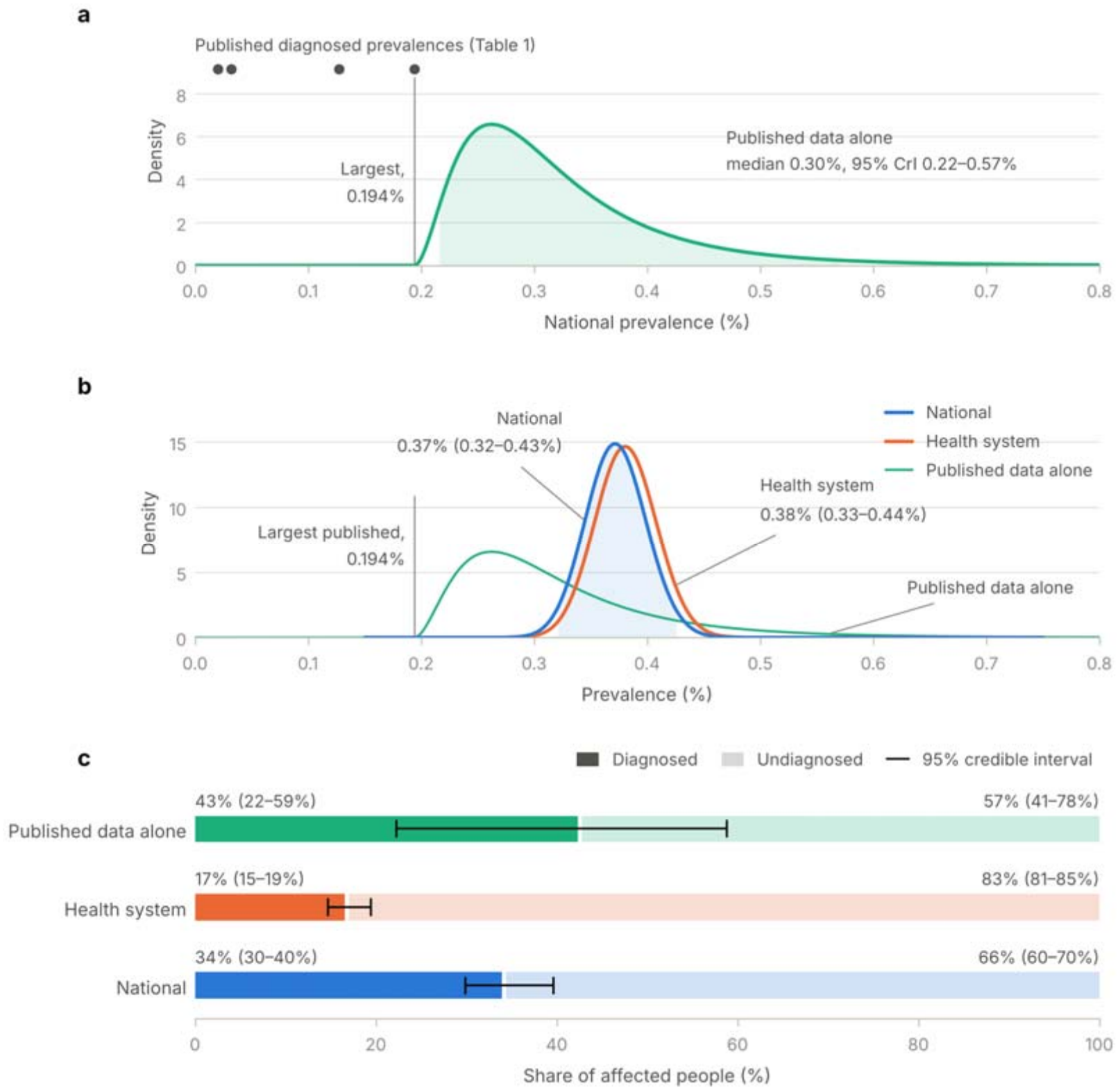
Prevalence of hEDS implied by published data and by the health-system estimate. a, National prevalence implied by the four published diagnosed prevalences alone (literature-only posterior; median 0.30%, 95% credible interval 0.22% to 0.57%, shaded). Dots mark the published values (Table 1); because each counts only diagnosed cases, prevalence cannot lie below the largest, 0.194%. b, Health-system (source-population) posterior, 0.38% (0.33% to 0.44%), and the estimated national posterior obtained by combining it with the distribution in a, 0.37% (0.32% to 0.43%, shaded); the distribution in a is repeated for reference. c, Shares of affected people with a diagnosis (solid) and without one (tinted), split at the posterior median; whiskers mark the 95% credible interval of the split. Rows show the shares implied by published data alone, taking the N3C diagnosed prevalence of 0.127% as the national diagnosed rate (diagnosed 43%, 22% to 59%); in the health system, the diagnosed prevalence of 0.064% divided by the health-system prevalence (diagnosed 17%, 15% to 19%); and nationally (diagnosed 34%, 30% to 40%; undiagnosed 66%, 60% to 70%).

### Defining confirmed hEDS cases in the health system

Formal evaluation in the health system’s Cardiovascular Genetics Program identified 900 patients diagnosed with hEDS under the 2017 criteria (89% female; median age at diagnosis 36 years; median time from first record to diagnosis 6.2 years). These diagnoses constitute the gold-standard labels for all subsequent analyses, and every feature for these patients derives exclusively from the pre-diagnostic observation window (Methods).

### Application of an hEDS screening score across the health system

We extracted a sample for estimating prevalence from the source population: all 1.4 million health-system patients meeting the basic inclusion criteria (Methods). The screening factorization yielded 40 factors, of which 12 met the retention criteria; retained factors corresponded to the anticipated hEDS clinical domains, including musculoskeletal instability, dysautonomia, gastrointestinal, allergic, and pain-fatigue presentations, with case-to-comparison lift ranging from 3.2 to 11.4. Nine factors met the ambiguous-factor criteria, representing non-specific presentations including chronic pain, anxiety, and migraine, and 19 factors, reflecting general healthcare patterns, were not used. Pain contributed to both groups: it loaded on the retained pain-fatigue factor, whereas the chronic pain factor designated ambiguous was expressed only modestly more often in cases than in comparison patients.

Screening scores were calculated (Methods) for all 1.4 million patients. Among the 900 confirmed cases, scores exceeded those of the source population (97th percentile median; 78% of cases above the 90th population percentile). Sampling by the design fractions drew n = 275,000 patients other than the confirmed cases: 141,000 from the highest-scoring 10% of the population (all included), 70,500 from the next 10% (half included), 42,300 from the next 30% (1 in 10), and 21,200 from the remaining 50% (3%); adding all 900 confirmed cases gave a cohort of 275,900 (Fig. 3). Weighted to the source population, the cohort represents N = 1.4 million patients, including D = 900 diagnosed hEDS cases, a diagnosed prevalence of 0.064% (1 in 1,570). The highest-scoring stratum was younger and more often female than the source population (72% female versus 58%; median age 38 versus 46 years), consistent with the recognized demography of diagnosed hEDS. Under fold-refitting cross-validation of the screen (Methods), 95% of held-out confirmed cases fell within the three upper strata, which cover the highest-scoring 50% of the population (95% interval 93% to 96%), concentrated in the highest stratum; affected patients whose pre-diagnostic records do not express the screened phenotype enter only through the lowest sampling stratum, so all model-based estimates refer to hEDS as it presents in coded records.

**Figure 3.**
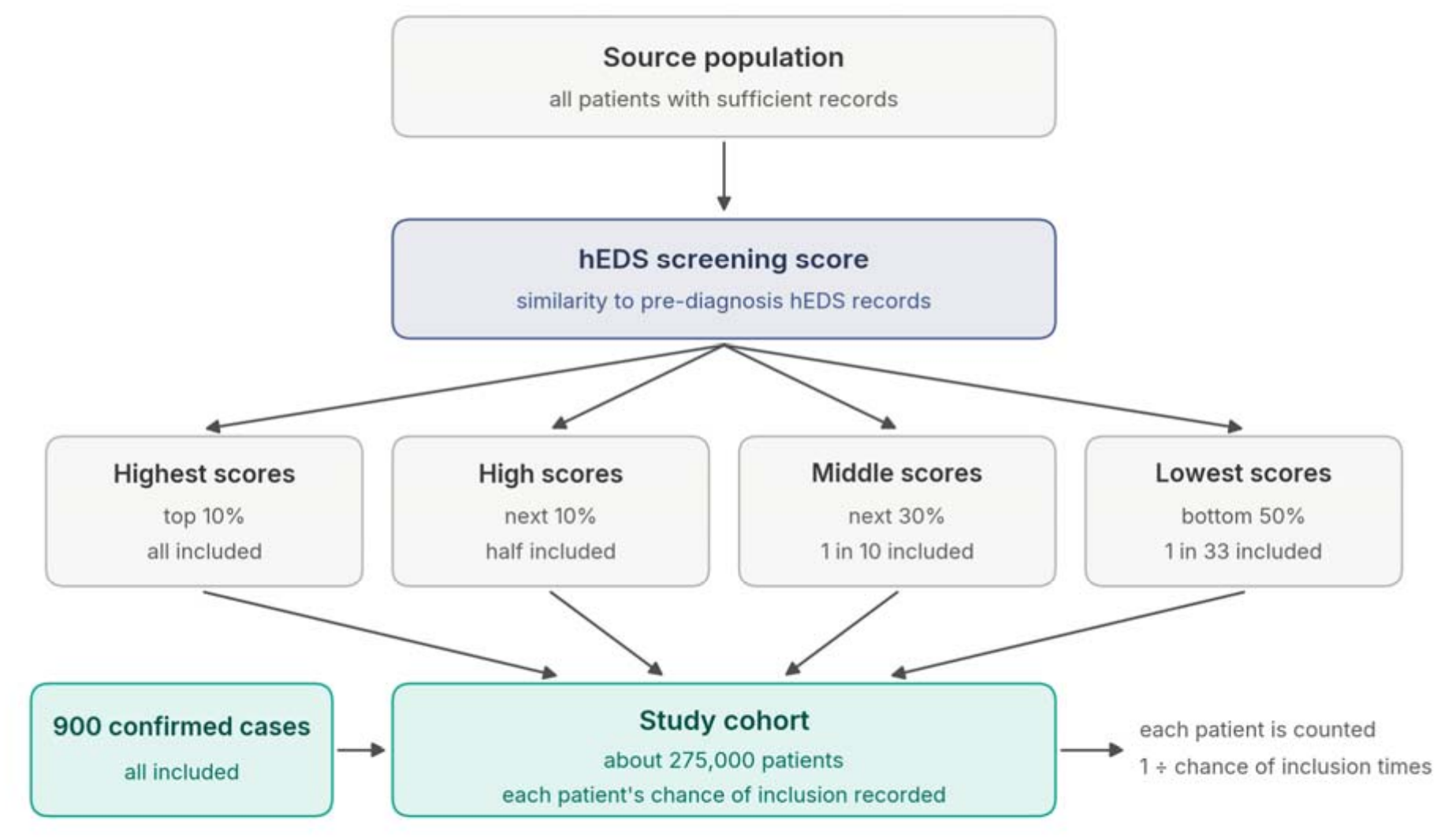
Construction of the study cohort. The source population comprised the 1.4 million health-system patients aged 17 years or older with at least 2 encounters spanning at least 12 months. Every patient was scored by the hEDS screening score, a measure of how closely the record resembles the pre-diagnostic records of confirmed cases, and patients other than the 900 confirmed cases were sampled by score stratum: all of the highest-scoring 10% (141,000 patients), half of the next 10% (70,500), 1 in 10 of the next 30% (42,300) and 3% of the remaining 50% (21,200). The 900 confirmed cases were all included, giving a cohort of 275,900. Each patient’s probability of inclusion was recorded, and every analysis weights a patient by the inverse of that probability, so that results refer to the source population.

### Identification of patients with probable undiagnosed hEDS

To detect undiagnosed disease, the cohort was modeled as a mixture of three patient classes, hEDS, its clinical mimics, and the general patient background, estimated jointly with a model of which affected patients receive a diagnosis (Methods); each undiagnosed patient thereby receives a posterior probability of unrecognized hEDS. At the calibration-set threshold (Methods), the model flagged 1,286 of the 155,500 patients in the evaluation set, a flag rate of 0.83%; 90 of the flags were confirmed cases scored without their labels (Methods). The fitted class structure was consistent with its design: the 900 confirmed cases concentrated in the hEDS class (mean posterior membership 0.86), the mimic class was populated predominantly by patients with ambiguous-factor screening profiles (71% of its posterior mass), and the background class carried 97% of the weighted population. The class densities were supported over simpler alternatives: held-out records were more probable under the shared-flow model than under a Gaussian mixture fit to the same embeddings, by 0.41 natural-log units per patient (about 1.5 times as probable, as a geometric mean), and by 0.87 (about 2.4 times) among held-out confirmed cases. Estimates were stable across the 5-seed ensemble, with the prevalence estimate varying by 0.02 percentage points, per-patient posteriors correlated at r = 0.96, and class assignments agreeing for 94% of patients. Marginal likelihood functioned as a measure of typicality: held-out patients fell within the fitted likelihood range, permuted embeddings fell below its 0.5th percentile, and 2% of cohort patients were classified as atypical rather than assigned to a class. Encoder-pretraining membership was only weakly recoverable from the embeddings: a linear probe predicting it achieved an area under the receiver operating characteristic curve of 0.541 (95% CI 0.538 to 0.544; Methods). Undiagnosed flagged patients resembled confirmed cases demographically (87% female; median age 37 years) but differed in care patterns, with fewer specialty encounters (0.8 versus 2.6 per year) and shorter follow-up, the time from first to last recorded encounter (4.1 versus 6.8 years), consistent with detection of patients outside the care settings in which diagnosis occurs.

### Validation of model flags by manual EHR review

The flagged probabilities were consistent with clinical adjudication: among the 10 manually reviewed charts (Methods), the confirmed fraction tracked the model posterior across bands: 2 of 2 confirmed above posterior 0.55, 2 of 4 between 0.30 and 0.55, and 0 of 4 below 0.30, against mean posteriors of 0.65, 0.41, and 0.18 respectively (Fig. 4). The diagnosis-probability function showed the expected structure: estimated diagnosis probability increased with calendar era, specialty contact, and follow-up duration, and was higher for female patients (2.4-fold at similar records), quantifying the recognition gradient the model corrects for; its population-level findings are taken up in the Discussion.

**Figure 4.**
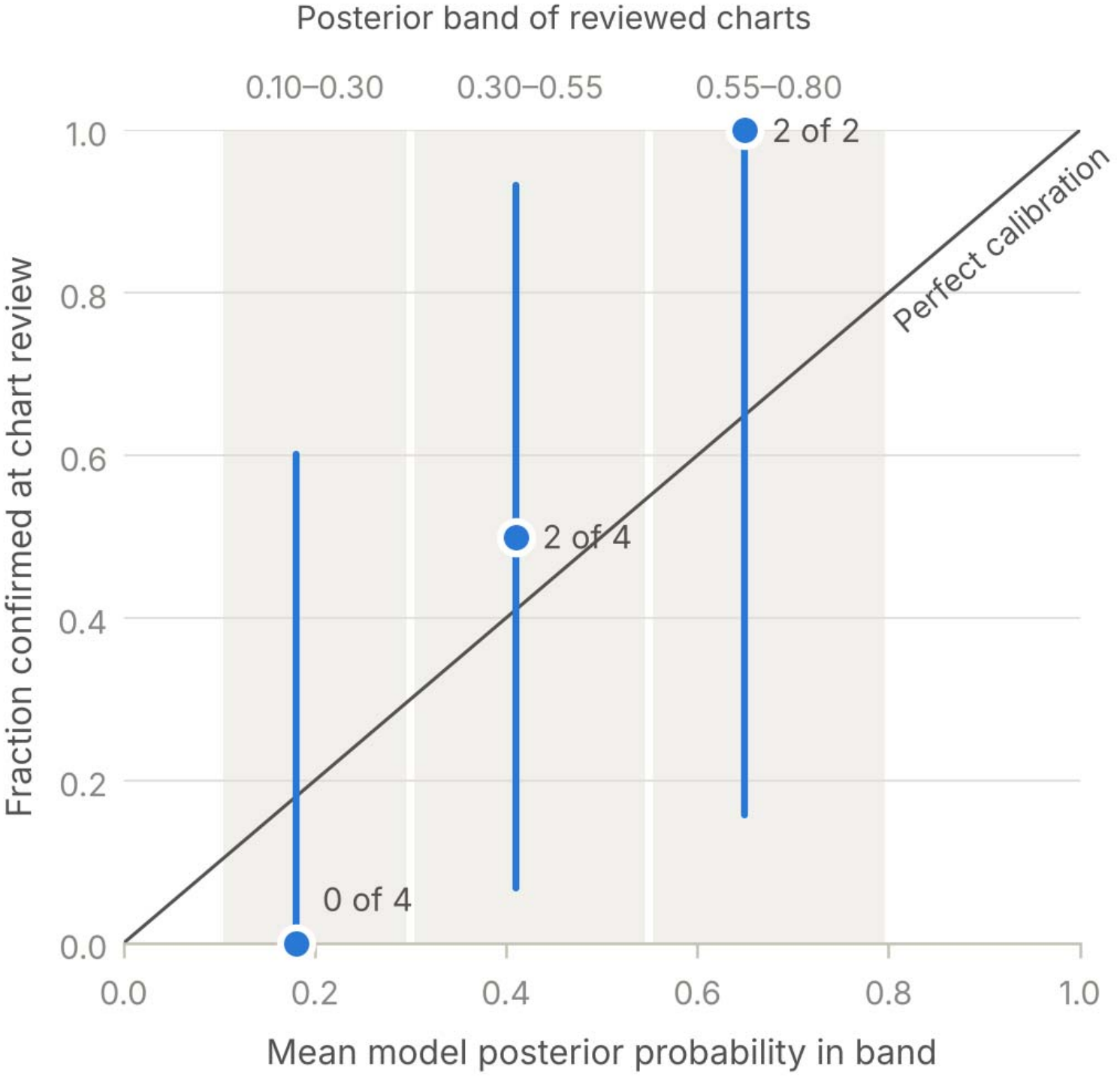
Chart review of flagged patients by posterior band. Fraction of reviewed charts confirmed as hEDS under the primary adjudication rule in each posterior band (0.10–0.30, 0.30–0.55 and 0.55–0.80; 4, 4 and 2 charts), plotted against the band’s mean model posterior (0.18, 0.41 and 0.65). Bars are exact (Clopper–Pearson) 95% confidence intervals^52^; the diagonal marks perfect calibration. Summed over the ten charts, the model’s posteriors predict 3.7 confirmations, and 4 were observed. The upper-band chart excluded before adjudication (Methods) is not shown.

Best-bin estimation applied to the model scores of the 1,286 flagged patients, with the 900 confirmed cases as the positive reference, estimated the flags’ positive predictive value (PPV) at 0.42 (SE 0.03; Beta(113, 156) by moment matching); excluding the 90 confirmed cases among the flags, the PPV of the 1,196 undiagnosed flags is 0.38. Chart review, which sampled undiagnosed flags, was concordant: 4 of 10 adjudicated charts were confirmed under the primary rule, and the review-only 95% interval (0.17 to 0.69) contained the score-based value for undiagnosed flags. A review of this size had a 1.3% probability of four or more confirmations if the true PPV were 0.10 or lower, enough to detect gross miscalibration of the score-based estimate. Combining the two gave the PPV distribution that enters the prevalence estimate (Beta (117, 162); mean 0.42, 95% interval 0.36 to 0.48; Fig. 5a), equivalently a false-discovery rate, 1 − PPV, with mode 0.58; under the strict adjudication rule (1 of 10 confirmed; Beta(114, 165)), the prevalence estimate below changed by 0.01 percentage points.

**Figure 5.**
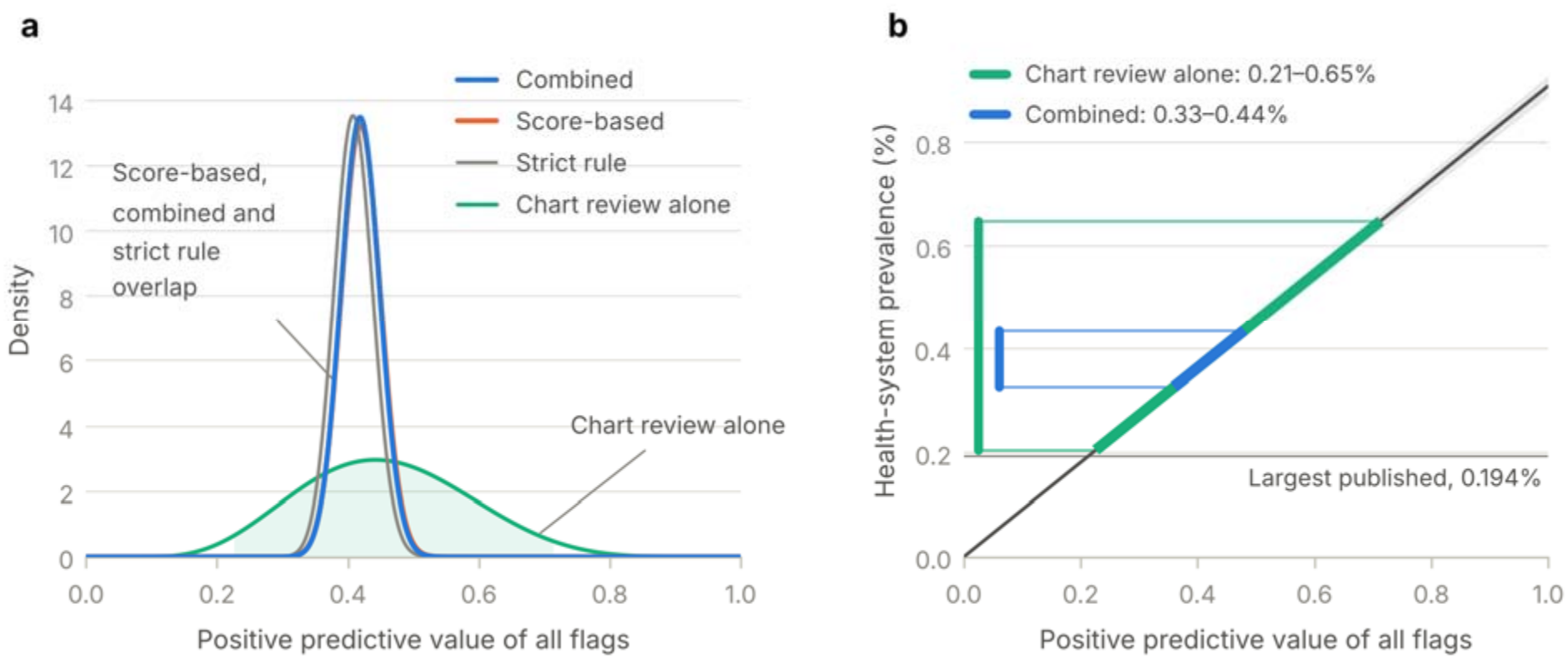
Positive predictive value of flags and the prevalence it implies. a, Distributions of the positive predictive value (PPV) of all 1,286 flags: the score-based estimate from best-bin estimation, Beta(113, 156); chart review alone, in which 4 of 10 undiagnosed flags were confirmed (Beta(5, 7) under a uniform prior), shown as the PPV of all flags it implies once the 90 confirmed cases among them are counted (95% interval 0.23 to 0.71, shaded); the combination of score and review, Beta(117, 162) (95% interval 0.36 to 0.48), which enters the prevalence model; and that combination under the strict adjudication rule, Beta(114, 165). The score-based, combined and strict-rule distributions nearly coincide. b, Health-system prevalence implied by PPV through the flag-rate identity, prevalence = PPV × r/Se, with flag rate r = 0.83% and sensitivity Se = 0.91 (line; shading, Se from 0.89 to 0.93). Colored segments mark the 95% PPV intervals from chart review alone and from the combination, and bars along the vertical axis the prevalence intervals they imply, 0.21% to 0.65% and 0.33% to 0.44%. The horizontal line marks the largest published diagnosed prevalence, 0.194%.

### Estimating prevalence within the health system from model detections and their measured error rates

Three measured inputs determine the source-population estimate: the observed flag rate, the cross-validated detection sensitivity (Se = 0.91, 95% interval 0.89 to 0.93), and the score-based, review-validated positive-predictive-value distribution. Propagating these distributions through the identity (Figs. 2b and 5b) yielded a source-population prevalence of 0.38% (95% credible interval 0.33% to 0.44%; 1 in 262, interval 1 in 230 to 1 in 304), an induced false-positive rate of 0.48% (0.43% to 0.53%), and an implied flag positive predictive value of 0.42 (0.36 to 0.48). The diagnosed fraction in the source population, the diagnosed prevalence of 0.064% divided by this estimate, was 17% (15% to 19%; Fig. 2c). The lower 95% credible bound on prevalence exceeded every published diagnosed prevalence at the completed review size, and enlarging the review in the prespecified precision analysis narrowed the interval only from above. The estimate was concordant with the mixture model’s internally estimated prevalence (0.38% versus 0.39%; Statistical model), obtained without the count identity or the review.

### Estimating national prevalence by combining the health-system estimate with published data

Updating the literature-only posterior with the health-system (source-population) estimate, entered without correction for the diagnosed fraction because model detections include undiagnosed cases, yielded a national prevalence of 0.37% (95% credible interval 0.32% to 0.43%), approximately 1 in 270 (1 in 235 to 1 in 312; Figs. 1f and 2b), slightly below the source-population estimate because the literature-only distribution centers on 0.30%. The posterior lies largely above the literature-only distribution, with more than 99.99% of posterior mass exceeding the largest published diagnosed prevalence. The national diagnosed fraction, unconstrained by published data alone (95% interval 22% to 59%), was estimated at 34% (30% to 40%), taking the N3C diagnosed prevalence^16^ as the national diagnosed rate (Fig. 2c). Applied to the United States population of 341.8 million^18^, these estimates imply 1.3 million affected individuals (95% interval 1.1 to 1.5 million), of whom 0.84 million (0.66 to 1.02 million) are undiagnosed. Under the strict adjudication rule, the national estimate was 0.36% (0.37% in the source population). hEDS, diagnosed in 1 in 788 individuals in the N3C network, is estimated here to affect approximately 1 in 270.

## Discussion

Although hEDS has long been recognized as underdiagnosed, its true prevalence and the extent of underdiagnosis have been difficult to reliably estimate due to limitations in conventional approaches to disease ascertainment. In this study, we leveraged the clinical complexity that has historically hindered recognition of hEDS—multisystem symptomatology, frequent healthcare utilization and fragmented care across specialties—to develop a geometric learning model that finds undiagnosed patients. The premise of our approach is that diagnostic information accumulates across clinical encounters but is unrecognized in the absence of a mechanism for integrating these observations^11,13^.

In a traditional care model, symptoms are typically evaluated one at a time, one visit at a time. In contrast, our model evaluates the longitudinal EHR in its entirety through a two-stage approach. First, a self-supervised encoder, trained on the records themselves without hEDS labels, compresses each patient’s entire EHR into a fixed-length representation. The representation contains no more information about the patient’s condition than the original record, but it enables integration of clinical information across encounters. Furthermore, because the encoder is not trained to predict hEDS, it is not explicitly optimized to reproduce existing clinical diagnoses. Second, a normalizing flow, an invertible transformation fitted to all records, maps these representations into a latent space in which each patient population is modeled as a Gaussian distribution with its own center and spread^14^. In our experiments, three distributions, or “clouds” (hEDS, diagnosed or not; clinical mimics of hEDS; and the general patient background), serve as reference populations against which each patient’s representation is evaluated. The mimic class is designed to capture the commoner conditions to which hEDS findings are often attributed (Introduction). By virtue of its invertibility, the flow preserves the information contained in the encoded representations and leaves the divergence between their distributions unchanged. The change-of-variables formula enables exact likelihood calculations under each fitted distribution. Because the transformation term is common to all three distributions and cancels in likelihood ratio calculations, the relative likelihood of hEDS is determined by the patient’s position relative to these distributions in latent space. By modeling the joint distribution of clinical features in each population, our approach accounts for patterns of symptom co-occurrence that are not specific to hEDS, including those associated with frequent healthcare utilization. Thus, while the normalizing flow adds no new information, it facilitates interpretation of the information already present in the EHR through a relatively simple decision rule^19^, transforming a clinical pattern dispersed across the medical record into a geometric signature.

A fundamental limitation of classifiers trained to predict recorded diagnoses is that they may learn the determinants of disease recognition rather than the manifestations of the disease itself. For an underdiagnosed condition such as hEDS, conventional supervised approaches may inadvertently classify undiagnosed patients as controls and perpetuate biases in disease ascertainment arising from differential access to healthcare and specialist evaluation^20^. Because this misclassification is systematic rather than random, increasing the size of the training dataset does not necessarily mitigate the problem. Furthermore, representations optimized to predict recorded diagnoses may discard clinical information that is relevant to the underlying disease but not to its recognition in clinical practice^21^. These considerations motivated our use of a self-supervised encoder trained independently of recorded diagnoses.

From a machine learning perspective, disease identification in this setting constitutes a positive-unlabeled learning problem, in which patients with confirmed hEDS represent labeled positives and the remainder of the population comprises an unknown mixture of affected and unaffected individuals. Although established approaches to positive-unlabeled learning can recover relative disease probabilities when labeled positives are randomly sampled from the affected population^22^, this assumption is unlikely to hold for hEDS. Rather, the probability of receiving a diagnosis may depend on the nature and severity of clinical manifestations, demographic characteristics, healthcare utilization, and access to specialty care. Under such circumstances, separating the probability of disease from the probability of disease recognition requires explicit modeling of the labeling process^23^, and estimation of the underlying disease prevalence remains a methodological challenge^24^.

Our approach addresses this challenge by jointly estimating disease prevalence and the probability of diagnosis, treating individuals without a recorded diagnosis as unlabeled rather than as true negatives. Importantly, although the flexibility of normalizing flows enables modeling of complex distributions^25^, it does not itself ensure identifiability of the underlying patient populations. Our prevalence estimates therefore depend on the assumptions detailed in the Methods, principally the existence of a region of the representation space that is occupied almost exclusively by patients with hEDS. Such identifiability assumptions are inherent to positive-unlabeled learning^23,26^, and we examined the robustness of our prevalence estimates to progressively relaxed versions of this assumption.

Beyond identifying patients with a high probability of undiagnosed hEDS, the ability to disentangle disease prevalence from disease recognition offers an opportunity to characterize the magnitude and determinants of underdiagnosis at a population level. Using a probability-based sampling strategy within a large health-system cohort, we estimate that hEDS affects 0.38%, or 1 in 262, of individuals in the health system (95% credible interval 0.33% to 0.44%). Our sampling design enriched for patients whose records most closely resembled those of confirmed cases while preserving known probabilities of inclusion, thereby enabling estimation of disease prevalence across the entire health-system population of 1.4 million individuals.

Importantly, our estimates account for undiagnosed disease and incorporate uncertainty in model performance. Integration of our health-system estimate with four published estimates of diagnosed prevalence yielded an estimated national prevalence of 0.37% (95% credible interval 0.32% to 0.43%), exceeding all previously published estimates. This is approximately three times the presently estimated national diagnosed prevalence of 0.127%, suggesting that two-thirds of individuals with hEDS remain undiagnosed.

Several complementary analyses support the robustness of our prevalence estimates. The approximately tenfold variation in published estimates of diagnosed prevalence may reflect differences in disease ascertainment and case definitions; for example, inclusion of diagnostic codes for joint hypermobility syndrome alongside those for EDS increased estimated diagnosed prevalence approximately sixfold in a population-based study in Wales^15^. Within our health system, the model-estimated positive predictive value fell within the credible interval derived from manual chart review, and an alternative prevalence estimate obtained directly from the mixture model, without incorporating chart review or the flag-based prevalence calculation, was highly concordant with our primary estimate (0.39% versus 0.38%), although both estimates derive from the same fitted model. Estimates also remained largely unchanged when more stringent adjudication criteria were applied (0.37% within the health system and 0.36% nationally).

These predictions are consistent with the diagnostic challenges reported in the clinical literature. Across diseases that are rare or perceived to be rare, the number of healthcare professionals consulted and a history of misdiagnosis are among the factors most strongly associated with prolonged diagnostic delays^27^. Cognitive biases, including diagnostic overshadowing^28^ and premature closure^29^, may further impede disease recognition. The challenges of hEDS ascertainment are compounded by changes in diagnostic criteria: among 131 patients previously diagnosed with hEDS, only 15% met the 2017 criteria, despite a similar burden of common comorbidities among those who did and did not meet these criteria^30^. Consistent with this, in a supplementary analysis the encoded records of patients first diagnosed with hEDS and of patients first diagnosed with hypermobility arthralgia, a presentation classed as HSD, overlapped closely before either diagnosis was made (Supplementary Fig. 1), in line with the recent recommendation that hEDS and HSD be recognized as a single clinical spectrum, to be called HSD^6^. Our estimate therefore likely includes patients who would meet the 2017 criteria for HSD rather than hEDS. Collectively, these observations support the premise that diagnosed prevalence may substantially underestimate the true prevalence of hEDS; our study provides a quantitative estimate of this discrepancy.

Our analyses further reveal substantial heterogeneity in the probability of disease recognition. Among individuals with similar EHR representations, the probability of diagnosis was higher among those with rheumatology, genetics or cardiology contact, those with longer follow-up, and those receiving care in more recent eras. These gradients are what the account in the Introduction predicts: if diagnosis waits on an encounter with a clinician who assembles findings across organ systems, specialty contact makes such an encounter more likely, and longer follow-up adds visits, each a further chance of one. Undiagnosed patients flagged by the model had fewer specialty encounters and shorter follow-up than confirmed cases (Results), as expected of patients still waiting for such an encounter. Notably, women were 2.4-fold more likely to have received a diagnosis than men. This finding may be attributable, in part, to sex-related differences in joint hypermobility, given that the 2017 diagnostic criteria incorporate age-specific, but not sex-specific Beighton score thresholds^4,31^. Consistent with the possibility of age- and sex-dependent ascertainment, a population-based study in Wales found that 72% of diagnosed males, compared with 41% of diagnosed females, received their diagnosis in childhood^15^. Nevertheless, the relative under-recognition of hEDS in men should not be interpreted as evidence that undiagnosed disease is predominantly male: women constituted 87% of patients flagged as potentially undiagnosed, compared with 89% of confirmed cases.

Although differences in clinical presentation and documentation cannot be fully disentangled from differences in disease recognition, our findings raise the possibility that the female predominance reported in clinically ascertained hEDS cohorts overestimates the underlying sex disparity in disease prevalence. More broadly, these findings underscore the importance of accounting for differential disease ascertainment when using EHR data to characterize disease epidemiology. Although prolonged diagnostic delays in hEDS are well documented, with a reported mean delay of 10.4 years^7^, diagnostic delay is an inherently incomplete measure of disease under-recognition, as it is estimated only among individuals who ultimately receive a diagnosis. Our findings suggest that for a substantial proportion of individuals with hEDS, the problem may not be delayed diagnosis but a diagnosis that is never made.

Our approach and findings are concordant with results from information theory. Shannon showed that a message spread across many noisy transmissions can be recovered reliably, but only by judging all of them together against every message that could have produced them^11^. In chronic kidney disease, clinicians already read the record this way: a slow decline in kidney function, invisible in any single creatinine value, becomes plain when the values are read together as a series. The record makes this easy, because the findings are repeated measurements of one quantity that a laboratory display lines up, and because the decline eventually yields a value that is conclusive on its own. For hEDS, the message is the patient’s underlying condition, the transmissions are findings recorded over years, and the noise enters through clinical observation and its record. Unlike creatinine values, these findings differ in kind, are recorded across organ systems and specialties, and do not become conclusive over time.

They are informative chiefly in combination, as the 2017 diagnostic criteria recognize^4^. We suggest that the mechanics of clinical medicine, together with the limits of human memory, prevent reading the message these records carry. Hellman and Cover made this precise with a thought experiment: a reader sees findings one at a time, can remember only a fixed number of states, such as a working diagnosis, and after each finding must say which of two explanations it favors^13^. Under these conditions, they proved that the best such reader cannot push its error below a floor, no matter how many findings arrive, and that the floor depends on three things: how many states the reader can remember, how far the most informative single finding can shift the odds, and the prior odds against the rarer explanation. When the most evidence a reader’s memory can hold falls short of those prior odds, the best such reader never chooses the rarer explanation at all. A specialist may fill those states with better evidence and weigh each finding more accurately, but is still limited by a working memory of a few items^32^. Because each hEDS finding is weak, arising also from commoner causes, and because hEDS is believed to be rare, all three terms of the floor are unfavorable and underdiagnosis is the expected outcome. At the commonly cited 1 in 5,000^10^, the prior odds against hEDS are about 5,000 to 1, roughly 19 times those at the prevalence estimated here, so the perception of rarity itself raises the bar that the evidence must clear, and correcting it lowers the bar. A model that holds the entire medical record and weighs its likelihood under every message that could have produced it, may escape this floor. For such a model, the chance of missing the condition falls exponentially as findings accumulate^12^. Our model is built to read this way, weighing each whole record against hEDS, its mimics and the general background, and so addresses all three terms: it holds the whole record rather than a few states, weighs its findings jointly rather than singly, including how they co-occur, and estimates prevalence from the data rather than assuming it. Consistent with this, a flag from our model carries a positive likelihood ratio of about 190 (sensitivity 0.91 in held-out confirmed cases, at a false-positive rate of 0.48%), raising the probability of hEDS in an undiagnosed patient from 0.32% to 38%.

The intended clinical application of our model is to facilitate referral of patients who might otherwise escape disease recognition. By integrating clinical information accumulated across years and specialties, the model can identify candidates for diagnostic evaluation while leaving the definitive assessment to clinicians with expertise in hEDS^4^. By prioritizing patients for expert evaluation rather than assigning diagnoses, this strategy retains its clinical utility even as formal diagnostic criteria evolve. However, such an approach must account for the limited availability of specialists, as illustrated by a UK survey in which 27% of respondents obtained their diagnosis privately^33^. With an estimated positive predictive value of 0.38 among the undiagnosed patients it flags, our model achieves approximately 120-fold enrichment over the 0.32% prevalence of undiagnosed hEDS in the health system, potentially enabling more efficient allocation of limited diagnostic resources. Furthermore, the diagnosis-probability function may help prioritize patients who are least likely to receive a diagnosis through conventional clinical pathways, including men and those without specialty care. Model-identified patients could also enlarge the cohorts available for biomarker and genetic studies of hEDS, which have been limited by the small number of diagnosed patients and by their selection toward recognizable presentations. Scaled from the evaluation sample to the health system, the approximately 10,800 undiagnosed flags would be expected to include about 4,000 patients with hEDS, more than four times the number of confirmed cases. Prospective clinical evaluation of patients sampled across the range of predicted disease probabilities would also provide an independent reference standard against which to validate model performance and prevalence estimates.

Several limitations warrant consideration. First, our estimates are contingent on the extent to which the hEDS phenotype is represented in the EHR. Our model is intended to capture a latent state, and its route there tolerates missing information: graph-based models degrade gracefully as data go missing^34,35^. It cannot, however, directly recover a finding that a clinician did not perceive or that the record did not keep, because the record reflects the process of care as well as the patient^36^. Individuals with limited healthcare utilization, incomplete documentation, or clinical manifestations not captured by the model may be less readily identified, potentially resulting in further underestimation of disease prevalence. Second, our study was conducted within a single health system. Extrapolation to national prevalence assumes that the underlying disease prevalence within our health system is broadly representative of that of the national population, an assumption that may be violated by geographic, demographic, or referral-related differences. Our health system’s specialty program for hEDS may also draw affected patients into the source population, and the source population was restricted to adults with repeated encounters, who are not representative of the national population. National estimates are also contingent on the assumed distribution of diagnosed fractions across published studies. Third, although manual EHR review by a single clinician provided complementary evidence of model performance, the small number of records reviewed and the absence of a comprehensive clinical assessment in the undiagnosed patients precluded definitive diagnostic adjudication.

Prevalence estimates based on EHR review alone had considerable uncertainty (0.21% to 0.65%), and the precision of our primary estimates therefore depends substantially on the model-derived estimates of positive predictive value. Prospective clinical evaluation in a larger, systematically sampled population is needed to address this limitation. Finally, pre-diagnostic EHR data from confirmed cases may contain clinical information generated during the diagnostic workup itself, potentially allowing the model to learn features associated with impending diagnosis rather than the underlying disease phenotype. Future analyses incorporating a temporal buffer between the observation window and the date of diagnosis would help assess the extent of this potential bias.

## Conclusion

Our findings suggest that hEDS is far more common than estimates of diagnosed prevalence indicate, affecting approximately 1 in 270 individuals in the United States, or 1.3 million people, two-thirds of whom remain undiagnosed. This estimate places hEDS well above conventional prevalence thresholds for rare diseases^37,38^. Underestimation of disease prevalence has far-reaching implications, from the consideration of hEDS in clinical differential diagnoses to the allocation of research funding and specialist resources. Beyond hEDS, the methodologic framework presented here—integrating self-supervised learning from longitudinal EHR data, generative modeling of disease and its mimics, and explicit modeling of disease recognition within a probability-based sampling design—may be applicable to other conditions characterized by multisystem manifestations, fragmented clinical care, and incomplete or biased disease ascertainment. For hEDS, model-guided referral for expert clinical evaluation offers a potential strategy for narrowing the diagnostic gap, while prospective assessment of a systematically sampled population would enable independent validation of our prevalence estimates.

## Methods

### Study overview

This study estimates the prevalence of hypermobile Ehlers-Danlos syndrome (hEDS), including undiagnosed disease, from the EHRs of a single health system, and from this derives a credible interval for national prevalence. A screening score learned from the pre-diagnostic records of confirmed cases was used to draw a probability sample from a defined source population, with every patient retaining a recorded, nonzero inclusion probability. Patient records, censored to pre-recognition observation windows, were encoded into fixed-length representations by a pretrained foundation model. A generative mixture model then estimated the distribution of hEDS, of its clinical mimics, and of the general patient background jointly with the probability that an affected patient receives a diagnosis, yielding for each undiagnosed patient a posterior probability of unrecognized disease. Source-population prevalence was estimated from the resulting detections within a Bayesian framework whose error rates were measured rather than assumed, and national prevalence and its credible interval by hierarchical synthesis of this estimate with published diagnosed-prevalence data. Model performance was assessed by cross-validation and by manual EHR review.

### Obtaining the study population

#### Study population

The study source population comprised all patients aged 17 years or older receiving care at the Mount Sinai Health System (New York, NY) with at least 2 encounters spanning at least 12 months (N = 1.4 million). This criterion was applied before screening and defines the population to which the source-population estimate refers. Data were drawn from AI-Ready Mount Sinai (AIRMS)^39^, a research data platform standardized to the OMOP Common Data Model^40^. The study was approved by the institutional review board of the Icahn School of Medicine at Mount Sinai with a waiver of informed consent.

#### Confirmed cases and observation windows

We identified 900 patients who were formally evaluated in the Mount Sinai Cardiovascular Genetics Program between 2017 and 2026 and received an official diagnosis of hEDS according to the 2017 International Classification guidelines. Throughout, features are quantities computed from a patient’s EHR: counts and rates of coded clinical concepts (condition, medication, procedure, and laboratory codes), the values and dates of those events, and the text of clinical notes. Two feature sets are used: annualized condition-concept rates for the screening score (Screening score), and the full coded-event sequence with note text as input to the record encoder (EHR foundational encoder). Both were computed exclusively from a censored observation window. For confirmed cases, the window comprised the 3–5 years preceding diagnosis, because post-diagnosis care (specialty referral, genetic testing, hEDS-associated coding) reflects recognition of the condition rather than its presentation. All other patients received observation windows of matched length ending at pseudo-index dates sampled from the calendar distribution of case diagnosis dates, and their features were computed identically.

#### Screening score

Because hEDS lacks a molecular marker and is frequently undiagnosed^4,7^, selection based on existing diagnosis codes would exclude the undiagnosed patients of primary interest. We therefore screened the source population using a score derived from the pre-diagnostic observation windows of confirmed cases. The screening features were the annualized condition-concept rates defined above, after excluding rare concepts; rates rather than counts were used to limit dependence on healthcare utilization. Non-negative matrix factorization^41^ was applied to the combined records of the 900 cases and 75,000 patients sampled at random from the source population, the comparison sample serving to distinguish case-specific patterns from those common to the general patient population. The factorization yielded 40 factors, each a non-negative weighting over condition concepts, with a patient’s loading quantifying expression of that factor in their record. For each factor, lift was defined as the ratio of mean loading among cases to mean loading among comparison patients. Factors were retained for the screening score if lift was at least 3, the factor was judged consistent with an hEDS clinical domain (musculoskeletal instability, pain–fatigue, dysautonomia, gastrointestinal, or allergic) by a clinician, and loadings were uncorrelated with encounter frequency. Musculoskeletal instability and pain reflect the defining features of the 2017 International Classification^4^; the remaining three domains are the comorbidity patterns most consistently reported in hEDS cohorts^3,7^. Factors with lift between 0.5 and 3, expressed at near-neutral to modestly elevated levels in cases relative to the general patient population, were designated ambiguous if they additionally met a minimum expression criterion among cases and were judged by a second reviewer to represent non-specific presentations overlapping the hEDS phenotype, such as chronic pain, fibromyalgia-type, anxiety, migraine, and functional gastrointestinal patterns. Pain was represented on both sides of this division: a pain-fatigue factor met the retention criteria, whereas a chronic pain factor expressed only modestly more often in cases than in comparison patients was designated ambiguous. The designation reflects that factor’s lack of specificity for hEDS in coded records rather than the clinical importance of pain in hEDS, and pain accompanied by other hEDS-domain features contributes to the screening score through the retained factors. Ambiguous factors were excluded from the screening score but retained to initialize the mimic class (Statistical model); remaining factors were not used. The screening score was the sum of loadings on retained factors. Loadings were computed for all patients by non-negative least squares against the fixed factor matrix, permitting the entire source population to be scored. Rank was selected by consensus stability across random restarts^42^; seeds, the rank grid, and retention thresholds were prespecified.

#### Cohort selection

Patients other than the confirmed cases were drawn by stratified random sampling with inclusion probability increasing in the screening score: 100% of patients above the 90th percentile of the source-population score distribution, 50% of the 80th–90th percentile stratum, 10% of the 50th–80th stratum, and 3% of the remainder. All 900 confirmed cases were included with probability 1, as in case–cohort designs^43^. Inclusion probability was kept positive for every patient because population-level estimation requires that no member of the source population be excluded by design; concentrating sampling at high scores places most of the cohort among patients with clinically plausible unrecognized hEDS, in whom case-finding and the boundary between hEDS and clinically similar conditions must be characterized, while the lowest stratum provides a random reference sample of the general patient population. Cohort size followed from these fractions rather than being fixed a priori (n = 275,000 sampled patients plus the 900 confirmed cases, 275,900 in all). Each patient’s inclusion probability was recorded, and model fitting and cohort-level summaries were weighted by its inverse^44^, so that they refer to the source population.

#### Screen validation

Because the score was derived from the confirmed cases’ records, screen performance was assessed by 5-fold cross-validation over all 900 confirmed cases: within each fold, the factorization, factor retention, and cutpoints were re-estimated using only that fold’s training cases (approximately 720) and the comparison sample, and held-out cases were scored under the resulting screen, so that every case received a score from a screen fit without its record. Screen sensitivity was estimated as the proportion of held-out cases falling within the three upper strata, pooled across folds. The screen used for cohort selection was fit on all 900 cases; this does not bias selection of unlabeled patients, whose inclusion depends only on their own records.

### Encoding the study population

#### EHR foundational encoder

Patient representations were derived from DecidEHR, a sheaf neural network^45,46^ that encodes a patient’s longitudinal record (coded conditions, medications, procedures, and laboratory measurements, with clinical notes as embeddings) into a single 128-dimensional embedding summarizing the clinical content and temporal structure of the record (Fig. 1a–c); no waveform or imaging data were used. A learned whole-record representation was used because the downstream analysis compares entire patient histories in a common space where clinically similar patients lie near one another. The encoder was pretrained by self-supervised learning, without diagnostic labels, on 1,750,000 adults from the same health system with at least 1 year of recorded history and at least 5 documented conditions, excluding patients already confirmed to have hEDS by the Cardiovascular Genetics Program; each pretraining record was truncated at a point sampled from a distribution over record lengths, so the encoder was trained on partial histories of all durations and the censored observation windows used in this study fall within its training distribution. The encoder was frozen thereafter, with no fine-tuning on hEDS labels.

#### Patient embeddings

For every study patient, the frozen encoder was applied to the censored observation window defined above (the pre-diagnostic window for confirmed cases and the matched pseudo-index window for all others), yielding a 128-dimensional embedding. Embeddings were whitened and reduced to 96 dimensions by principal-component analysis fit on the study cohort, with small Gaussian regularization noise added to prevent degenerate density estimates; these vectors constitute the sole model input downstream.

#### Overlap between pretraining and study populations

Patients whose hEDS had been confirmed by the Cardiovascular Genetics Program when the pretraining sample was drawn were excluded from it, so that the encoder would not be trained on their records; patients with hEDS diagnosed elsewhere were not excluded. As a result, 11.9% of the study cohort, but only 7 of the 900 confirmed cases, all confirmed after the sample was drawn, had contributed records to encoder pretraining. Pretraining itself used no diagnostic labels, and all study embeddings were computed on censored windows, whereas pretraining ingested complete and truncated timelines, including post-diagnosis records of the 7 overlapping cases. Separation of pretraining members in embedding space was assessed with a linear probe predicting pretraining membership from the embeddings (Results). Case-level performance was also assessed stratified by pretraining membership and after excluding overlapping patients.

### Modeling undiagnosed disease

#### Statistical model

We modeled the study population as a mixture of three latent classes: patients with hEDS, diagnosed or not; patients whose records share features common in hEDS but not specific to it (hereafter, mimics), such as fibromyalgia-type pain, anxiety, migraine, and functional gastrointestinal patterns; and the general patient background. Class membership is observed only for the 900 confirmed cases and is otherwise latent: no patient was labeled as a mimic, and the mimic class is defined only through its initialization, described below. Because the boundary of greatest clinical consequence lies between hEDS and these presentations, they were given their own class. Hypermobility spectrum disorder (HSD)^17^ was not modeled as a mimic, because it shares the defining musculoskeletal features of hEDS and overlapped closely with it in pre-diagnostic records (Discussion; Supplementary Fig. 1). Each class was characterized by the density of its patients’ embeddings, following the FlowGMM construction^14^: a normalizing flow^25^, an invertible neural transformation under which densities are evaluated exactly by change of variables, maps embeddings to a latent space in which each class follows its own Gaussian (Fig. 1d,e). A single transformation was shared across classes, which lets the 900-case hEDS class be located in a space shaped by the full cohort and cancels the transformation from all between-class density ratios. FlowGMM assumes that labels are missing at random and that the sample represents the population; clinical data satisfy neither assumption, and we extended the construction in three ways. First, labels arise from a selection process: diagnosis was modeled as acting only on patients with hEDS, with probability log-linear in the latent coordinates and access-related covariates (sex, calendar era, follow-up duration, utilization, and specialty contact), meaning that the logarithm of the probability is a weighted sum of these terms, constrained so that no patient’s probability exceeds 1; the function was estimated jointly with the class densities. We chose this form over a logistic one because it makes the correction described next exact and expresses each covariate’s association as a fold-change in the probability of diagnosis. Joint estimation corrects the hEDS class for recognition bias: confirmed cases are a sample of hEDS weighted toward diagnosable presentations, and because the diagnosis probability is log-linear in the latent coordinates, this weighting shifts the observed cases’ latent Gaussian by an analytically known offset along the propensity gradient, so that the distribution of the disease, rather than of its recognition, is recovered. Symmetrically, each undiagnosed patient’s class posterior is discounted by their estimated probability of having been diagnosed if affected: a patient undiagnosed despite high predicted recognition is down-weighted, and one whose lack of diagnosis is explained by limited access is not. Second, the hEDS mixture weight, the prevalence, is the scientific target rather than a nuisance parameter: it was estimated under the constraint that prevalence times mean diagnosis probability equals the diagnosed prevalence of the source population (D /N, the weighted count of confirmed cases over the source-population size). Because this separation rests on assumptions (that, given disease status, diagnosis depends only on recorded covariates and the embedding; that some region of embedding space is occupied essentially only by hEDS patients, in practice together with HSD that presents like hEDS (Discussion); and that embeddings retain the disease-relevant record content), the model-based estimate is accompanied by the range of prevalence consistent with graded violations of the second assumption, treating prevalence as partially identified. Third, because the cohort deliberately over-represents high-scoring patients, every likelihood contribution was weighted by inverse inclusion probability, so that the fitted densities, prevalence, and diagnosis-probability function refer to the source population rather than the screened cohort. Confirmed cases entered with known class; the mimic class was initialized softly, without fixing labels, from patients whose screening-factor profiles were dominated by the ambiguous factors (Screening score); and the background class was anchored by the random low-score sample.

#### Model outputs

The fitted model yields exact class-conditional densities, the probability distribution of patient embeddings within each of the three classes, and every model-based quantity in this study is derived from them. First, for any patient the model returns a full posterior over the three classes rather than a binary score, so that the probability of unrecognized hEDS is always accompanied by its differential: whether the plausible alternative for that patient is a mimicking condition or the general background, which should be clinically distinct situations.

Second, each posterior probability is an explicit product of three separately auditable factors: the evidence ratio between class densities, the estimated prevalence, and the discount for having remained undiagnosed. This decomposability motivated a generative model over a discriminative classifier. Third, the operating characteristics of any case-finding rule are computed within the model rather than assumed: the sensitivity among undiagnosed patients and the false-positive rate at any probability threshold, and the expected number of true cases among any number of top-ranked patients, which sets chart-review budgets in advance.

Patients whose posterior probability of hEDS, computed as if undiagnosed, exceeded the threshold of 0.10, set as described under Model estimation and validation, are termed flags; the evaluation set contained 1,286, including 90 confirmed cases scored without their labels (Source-population prevalence). Fourth, the estimated prevalence, together with the estimated fraction of affected patients already diagnosed, yields the expected number of undiagnosed patients in the source population. Fifth, the fitted diagnosis-probability function is itself a finding: it characterizes the presentations and patient groups that current diagnostic practice fails to reach. Finally, the marginal density provides a continuous measure of typicality, so that patients whose embeddings are improbable under all three classes are identified as atypical rather than forced into a class. All parameters were estimated by maximum weighted likelihood, as described below.

#### Model estimation and validation

Patients were partitioned before model fitting into development (70%), calibration (15%), and test (15%) sets, with the 900 confirmed cases divided proportionally (approximately 630/135/135); every case was scored by a screen fit without its record (Screen validation). Model parameters were estimated on the development set in stages: the shared flow was fit to all embeddings without labels; the hEDS class was anchored by the confirmed cases and the mimic class by soft priors derived from the ambiguous factors, annealed to zero during training; the diagnosis-probability function and prevalence were estimated with class densities held fixed; and all parameters were then jointly refined by maximum weighted likelihood. Training was repeated across 5 random seeds; reported estimates are ensemble medians, and stability was summarized by the range of the prevalence estimate, the correlation of per-patient posteriors, and the agreement of class assignments across seeds. The flag threshold was set on the calibration set, before any test-set evaluation, as the posterior probability at which the expected positive predictive value of flags equaled 0.40. Sensitivity (Se) was estimated over all 900 confirmed cases using the folds of the screen validation: within each fold, that fold’s cases were relabeled as undiagnosed and the model was refit, Se is the proportion of these held-out cases whose posterior exceeded the threshold, and detection counts pooled across folds specify a Beta posterior. Pooling over all cases gives sensitivity the precision that the prevalence identity requires, which the 135 test-set cases alone would not; a recognition-corrected sensitivity was obtained by reweighting held-out cases by the inverse of their estimated diagnosis probability. To assess whether the flow was warranted, held-out log-likelihood was compared with that of a class-conditional Gaussian mixture fit to the same embeddings, overall and among held-out confirmed cases. Typicality was assessed against a negative control of embeddings whose coordinates were independently permuted across patients, and patients below the 0.5th percentile of the fitted marginal likelihood were classified as atypical. Calibration was assessed by grouping flagged patients by posterior probability and comparing the adjudicated confirmation fraction in each group with the mean posterior (Chart review). All test-set and validation metrics were additionally computed stratified by encoder-pretraining membership.

#### Diagnosis-probability analyses

Associations of the access covariates with diagnosis probability were summarized as fold-changes conditional on the record embedding. The share of variance in the linear predictor attributable to the embedding and to the access covariates was computed under both orders of attribution, and the component shared between them is reported separately, because record content itself partly reflects access to care. To separate the composition of the flagged population from the ranking rule, undiagnosed patients were re-ranked by the class-density ratio with the diagnosis-probability discount removed, a set of equal size to the flag set was retained, and its overlap and composition were compared with the flag set.

### Estimating prevalence

#### Chart review

Undiagnosed flagged patients were selected for manual EHR review by stratified sampling across three posterior bands (0.55 to 0.80, 0.30 to 0.55, and 0.10 to 0.30), with charts allocated to each band in proportion to its share of undiagnosed flags. Each chart was rated by one clinician, blinded to model scores and posterior band, on a four-level scale: highly suggestive of hEDS, suggestive, no evidence, or unratable. Under the primary adjudication rule, charts rated highly suggestive or suggestive were considered confirmed and all others, including unratable charts, unconfirmed. Because absence of documented features does not establish absence of disease, counting unconfirmed charts as non-confirmations, as the estimates below do, makes the review-based positive predictive value conservative. A strict rule, under which only highly suggestive ratings counted as confirmation, was applied as a sensitivity analysis. Of 11 charts reviewed, one upper-band chart was excluded before adjudication because review identified a probable alternative diagnosis, leaving 10 adjudicated charts (2, 4, and 4 per band, from highest to lowest).

#### Prevalence estimation

Prevalence was estimated in two stages: a source-population estimate derived from model detections, and a national estimate from hierarchical Bayesian synthesis of this value with published data.

#### Source-population prevalence

The estimate derives from the identity relating the flag rate to prevalence and model error rates. Flags were evaluated in a simple random sample of 155,500 patients, about 11% of the source population, which represents that population without weighting. Evaluation-sample patients in the development set entered model fitting without labels, as did the confirmed cases in each sensitivity fold. Every patient in this evaluation set was scored as if undiagnosed: confirmed cases among them (about 100) received the posterior from the cross-validation fold in which their labels were withheld, the procedure that defines Se (Model estimation and validation), and counted as flags when that posterior exceeded the threshold. The flag rate r = 1,286/155,500 (0.83%) therefore counts every flagged patient, diagnosed or not, and satisfies r = Se·π + FPR·(1 − π), where π is the prevalence of hEDS, diagnosed or not, Se sensitivity, and FPR the false-positive rate. Equivalently, π = PPV·r/Se, where PPV = Se·π/r is the positive predictive value of flags. Binomial uncertainty in r was negligible at this denominator. Sensitivity entered as the cross-validation Beta posterior (Se = 0.91; Model estimation and validation). Because confirmed cases are weighted toward recognizable presentations, this value is conservative for prevalence: the recognition-corrected sensitivity is lower and would raise the estimate, and it was examined as a sensitivity analysis. The false-positive rate cannot be estimated directly: no confirmed-negative cohort exists, and absence of documented hEDS features does not establish absence of disease. It is bounded below by zero and above by r. The positive predictive value of flags was estimated primarily from model scores: best-bin estimation^47^, a mixture-proportion estimator, was applied to the scores of the 1,286 flagged patients with the 900 confirmed cases as the positive reference, and the estimate and its standard error were converted by moment matching to a Beta distribution with equal mean and variance. Chart review provided independent clinical validation: this distribution was updated conjugately with the review counts under the primary adjudication rule to give the distribution entering the joint model, and with the counts under the strict rule as a sensitivity analysis. Because the review sampled only undiagnosed flags, whereas the confirmed cases among the flags are true positives, updating with the review is conservative for prevalence. Review size was assessed by its ability to detect gross miscalibration of the score-based estimate (Results) and by a precision analysis. The joint model has two free parameters, prevalence and sensitivity; given r, the false-positive rate and positive predictive value are determined by these through the identity. The posterior over (π, Se), the product of the cross-validation Beta posterior on Se, the combined positive-predictive-value distribution evaluated at the implied positive predictive value, and a prior uniform over the admissible prevalence range, restricted to the region where the implied false-positive rate lies within its bounds, was computed by numerical integration on a two-dimensional grid, with posteriors for the false-positive rate and positive predictive value obtained by change of variables. A complementary count-form analysis on the weighted cohort bounds prevalence below by the diagnosed prevalence of the source population.

#### National prevalence

National prevalence was assigned a uniform prior between 0% and 5% and updated by two classes of evidence. The four published estimates^10,15,16^ measure diagnosed prevalence, the product of true prevalence and the fraction of affected individuals who have received a diagnosis; each contributed a binomial likelihood on its reported figure (at these population sizes the likelihood does not depend on population size, so the textbook figure, which reports none, enters in the same way), with the study-level diagnosed fraction marginalized over a Beta(2, 3) distribution. Counts of all EDS types were taken as counts of hEDS, the most common type^3^; each study’s diagnosed fraction absorbs the remaining differences in case definition. The resulting literature-only posterior was then updated by the source-population posterior from the first stage, entered as a likelihood term without correction for the diagnosed fraction because model detections include undiagnosed cases; updating in this order is equivalent to joint synthesis. The posterior was computed by numerical integration on a one-dimensional grid over national prevalence. We report posterior medians with 95% equal-tailed credible intervals for national prevalence; the national diagnosed fraction, taking the N3C diagnosed prevalence^16^, the only U.S. estimate targeting hEDS, as the national diagnosed rate; and the implied number of affected individuals in the United States^18^, from which the number undiagnosed was obtained by subtracting the number with a recorded diagnosis implied by that rate. Sensitivity analyses examined the diagnosed-fraction prior, exclusion of the broadened-definition estimate, and the adjudication rule. Concordance with the mixture model’s internal prevalence estimate (Statistical model) was assessed.

#### Software

Analyses were performed in Python using PyTorch^48^, NumPy^49^, and SciPy^50^.

#### Data availability

The EHR data used in this study contain protected health information and cannot be shared.

#### Code availability

Code for the screening score, mixture model, and prevalence framework is available from the corresponding authors on reasonable request.

## Declarations

### Ethics approval

The Mount Sinai Institutional Review Board approved this study.

### Competing interests

The authors declare no competing interests.

### Funding

This work was supported by the Paul and Jenna Segal Family Foundation. This work was supported in part through the computational and data resources and staff expertise provided by Scientific Computing and Data at the Icahn School of Medicine at Mount Sinai and supported by the Clinical and Translational Science Awards (CTSA) grant UL1TR004419 from the National Center for Advancing Translational Sciences. Research reported in this publication was also supported by the Office of Research Infrastructure of the National Institutes of Health under award number S10OD026880 and S10OD030463. The content is solely the responsibility of the authors and does not necessarily represent the official views of the National Institutes of Health. The funders played no role in study design, data collection, analysis and interpretation of data, or the writing of this manuscript.

## Supplementary figures

**Supplementary Figure 1.**
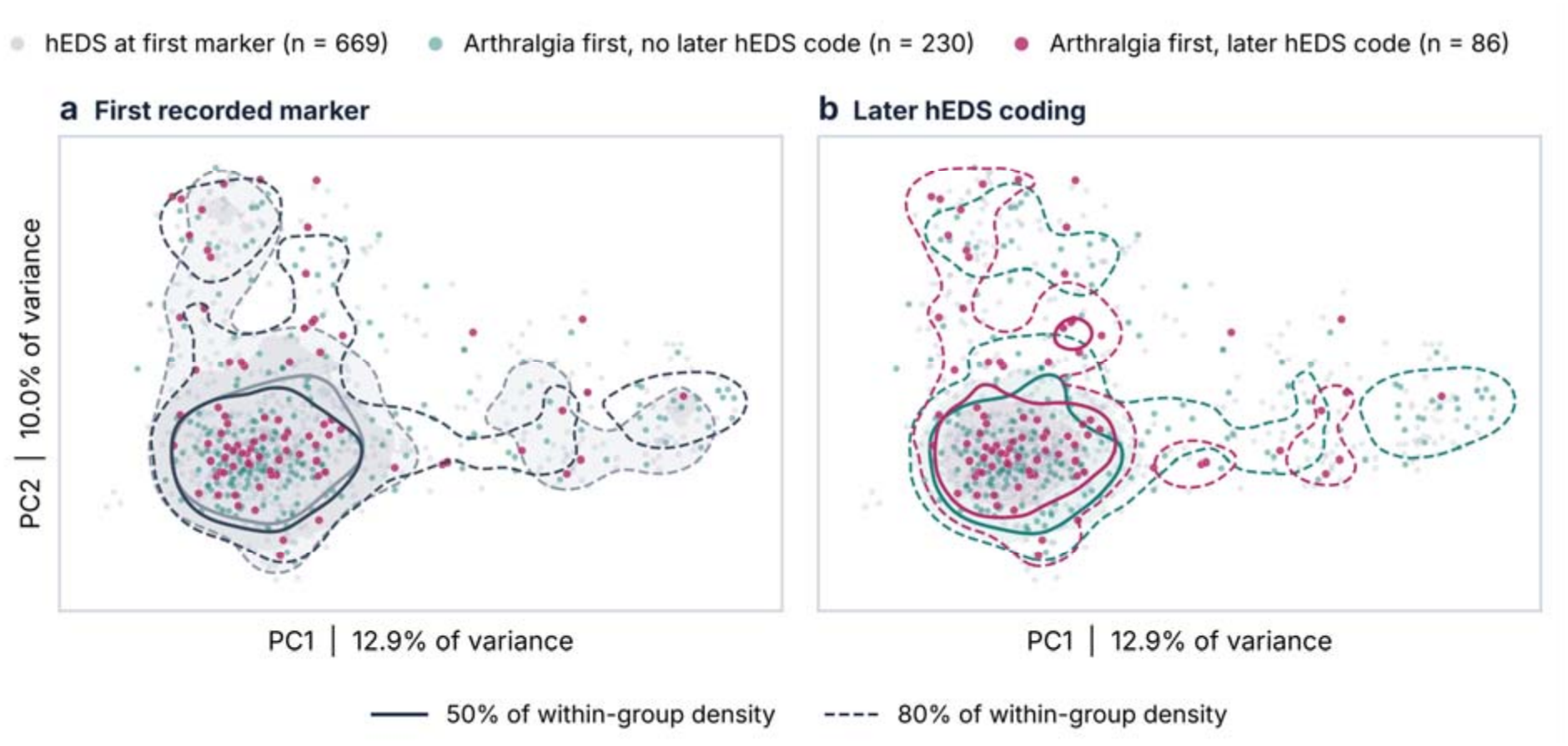
Pre-diagnostic records of patients first diagnosed with hEDS or with hypermobility arthralgia. Encoded records of 985 patients, each ending one month before the patient’s first recorded marker (a diagnosis code for hEDS or for hypermobility arthralgia), projected onto the first two principal components (PC1, 12.9% of variance; PC2, 10.0%). Both panels show the same patients on the same axes: hEDS at the first marker (gray; n = 669), hypermobility arthralgia first with no later hEDS code (teal; n = 230), and hypermobility arthralgia first with a later hEDS code (magenta; n = 86). Lines enclose the highest-density regions containing 50% (solid) and 80% (dashed) of each group’s estimated density. a, Patients whose first marker was hEDS (gray lines) and all patients whose first marker was hypermobility arthralgia (dark lines). b, Arthralgia-first patients split by whether an hEDS code was later recorded (teal and magenta lines).

## Notes

### Competing Interest Statement

The authors have declared no competing interest.

### Author Declarations

The IRB of the Icahn School of Medicine at Mount Sinai gave ethical approval for this work.

## References

1. Rubio-Tapia, A., Ludvigsson, J. F., Brantner, T. L., Murray, J. A. & Everhart, J. E. The prevalence of celiac disease in the United States. Am. J. Gastroenterol. 107, 1538–1544 (2012).

2. de Ferranti, S. D. et al. Prevalence of familial hypercholesterolemia in the 1999 to 2012 United States National Health and Nutrition Examination Surveys (NHANES). Circulation 133, 1067–1072 (2016).

3. Tinkle, B. et al. Hypermobile Ehlers-Danlos syndrome (a.k.a. Ehlers-Danlos syndrome type III and Ehlers-Danlos syndrome hypermobility type): clinical description and natural history. Am. J. Med. Genet. C 175, 48–69 (2017).

4. Malfait, F., et al. The 2017 international classification of the Ehlers-Danlos syndromes. Am. J. Med. Genet. C 175, 8–26 (2017). 10.1002/ajmg.c.31552

5. Malfait, F., et al. The Ehlers-Danlos syndromes. Nat. Rev. Dis. Primers 6, 64 (2020).

6. Mendoza-Londono, R., et al. The Road to 2026 Steering Committee: review of the Ehlers-Danlos syndromes and hypermobility spectrum disorders, and rationale for classification and nomenclature recommendations. Am. J. Med. Genet. C 10.1002/ajmg.c.70056 (2026).

7. Halverson, C. M. E., Cao, S., Perkins, S. M. & Francomano, C. A. Comorbidity, misdiagnoses, and the diagnostic odyssey in patients with hypermobile Ehlers-Danlos syndrome. Genet. Med. Open 1, 100812 (2023). 10.1016/j.gimo.2023.100812

8. Weed, L. L. Medical records that guide and teach. N. Engl. J. Med. 278, 593–600 and 652–657 (1968).

9. Pearl, J. Probabilistic Reasoning in Intelligent Systems: Networks of Plausible Inference (Morgan Kaufmann, 1988).

10. Steinmann, B., Royce, P. M. & Superti-Furga, A. in Connective Tissue and Its Heritable Disorders: Molecular, Genetic, and Medical Aspects (eds Royce, P. M. & Steinmann, B.) 351–407 (Wiley-Liss, 1993).

11. Shannon, C. E. A mathematical theory of communication. Bell Syst. Tech. J. 27, 379–423 and 623–656 (1948).

12. Cover, T. M. & Thomas, J. A. Elements of Information Theory 2nd edn (Wiley, 2006).

13. Hellman, M. E. & Cover, T. M. Learning with finite memory. Ann. Math. Stat. 41, 765–782 (1970). 10.1214/aoms/1177696958

14. Izmailov, P., Kirichenko, P., Finzi, M. & Wilson, A. G. Semi-supervised learning with normalizing flows. In Proc. 37th International Conference on Machine Learning, PMLR 119, 4615–4630 (2020).

15. Demmler, J. C., et al. Diagnosed prevalence of Ehlers-Danlos syndrome and hypermobility spectrum disorder in Wales, UK: a national electronic cohort study and case–control comparison. BMJ Open 9, e031365 (2019). 10.1136/bmjopen-2019-031365

16. Pearson, M. L., Laraway, B. J., Elias, E. R., Bilousova, G. & Haendel, M. A. More common than we thought: hypermobile Ehlers-Danlos syndrome, comorbidity burden, and long COVID risk in a national cohort. PLOS Digit. Health 5, e0001707 (2026). 10.1371/journal.pdig.0001707

17. Castori, M. et al. A framework for the classification of joint hypermobility and related conditions. Am. J. Med. Genet. C 175, 148–157 (2017). 10.1002/ajmg.c.31539

18. U.S. Census Bureau. Vintage 2025 national and state population estimates: resident population of the United States, July 1, 2025 (released January 27, 2026).

19. Xu, Y., Zhao, S., Song, J., Stewart, R. & Ermon, S. A theory of usable information under computational constraints. In International Conference on Learning Representations (2020).

20. Mullainathan, S. & Obermeyer, Z. Does machine learning automate moral hazard and error? Am. Econ. Rev. 107, 476–480 (2017). 10.1257/aer.p20171084

21. Tishby, N., Pereira, F. C. & Bialek, W. The information bottleneck method. In Proc. 37th Annual Allerton Conference on Communication, Control and Computing 368–377 (1999).

22. Elkan, C. & Noto, K. Learning classifiers from only positive and unlabeled data. In Proc. 14th ACM SIGKDD International Conference on Knowledge Discovery and Data Mining 213–220 (ACM, 2008).

23. Bekker, J., Robberechts, P. & Davis, J. Beyond the selected completely at random assumption for learning from positive and unlabeled data. In Machine Learning and Knowledge Discovery in Databases (ECML PKDD 2019) 71–85 (Springer, 2020). 10.1007/978-3-030-46147-8_5

24. Kumar, P. & Lambert, C. G. Positive unlabeled learning selected not at random (PULSNAR): class proportion estimation without the selected completely at random assumption. PeerJ Comput. Sci. 10, e2451 (2024). 10.7717/peerj-cs.2451

25. Papamakarios, G., Nalisnick, E., Rezende, D. J., Mohamed, S. & Lakshminarayanan, B. Normalizing flows for probabilistic modeling and inference. J. Mach. Learn. Res. 22, 1–64 (2021).

26. Łazęcka, M., Mielniczuk, J. & Teisseyre, P. Estimating the class prior for positive and unlabelled data via logistic regression. Adv. Data Anal. Classif. 15, 1039–1068 (2021). 10.1007/s11634-021-00444-9

27. Faye, F. et al. Time to diagnosis and determinants of diagnostic delays of people living with a rare disease: results of a Rare Barometer retrospective patient survey. Eur. J. Hum. Genet. 32, 1116–1126 (2024). 10.1038/s41431-024-01604-z

28. Jones, S., Howard, L. & Thornicroft, G. ‘Diagnostic overshadowing’: worse physical health care for people with mental illness. Acta Psychiatr. Scand. 118, 169–171 (2008). 10.1111/j.1600-0447.2008.01211.x

29. Graber, M. L., Franklin, N. & Gordon, R. Diagnostic error in internal medicine. Arch. Intern. Med. 165, 1493–1499 (2005).

30. McGillis, L., et al. Utilization of the 2017 diagnostic criteria for hEDS by the Toronto GoodHope Ehlers-Danlos syndrome clinic: a retrospective review. Am. J. Med. Genet. A 182, 484–492 (2020).

31. Remvig, L., Jensen, D. V. & Ward, R. C. Epidemiology of general joint hypermobility and basis for the proposed criteria for benign joint hypermobility syndrome: review of the literature. J. Rheumatol. 34, 804–809 (2007).

32. Cowan, N. The magical number 4 in short-term memory: a reconsideration of mental storage capacity. Behav. Brain Sci. 24, 87–114 (2001). 10.1017/S0140525X01003922

33. Berg, K. & Dockrell, D. The lived experience of hypermobile Ehlers-Danlos syndrome and hypermobility spectrum disorders in the United Kingdom: findings from a national cross-sectional survey. Disabil. Rehabil. (2026). 10.1080/09638288.2026.2646723

34. You, J., Ma, X., Ding, D. Y., Kochenderfer, M. & Leskovec, J. Handling missing data with graph representation learning. Adv. Neural Inf. Process. Syst. 33, 19075–19087 (2020).

35. Rossi, E. et al. On the unreasonable effectiveness of feature propagation in learning on graphs with missing node features. Proc. Mach. Learn. Res. 198, 11:1–11:16 (2022).

36. Agniel, D., Kohane, I. S. & Weber, G. M. Biases in electronic health record data due to processes within the healthcare system: retrospective observational study. BMJ 361, k1479 (2018). 10.1136/bmj.k1479

37. Rare Diseases Act of 2002, Pub. L. No. 107-280, 116 Stat. 1988 (United States, 2002).

38. Regulation (EC) No 141/2000 of the European Parliament and of the Council of 16 December 1999 on orphan medicinal products. Off. J. Eur. Communities L 18, 1–5 (2000).

39. Guerrero, P. et al. The AIR·MS data platform for artificial intelligence in healthcare. JAMIA Open 8, ooaf145 (2025). 10.1093/jamiaopen/ooaf145

40. Hripcsak, G. et al. Observational Health Data Sciences and Informatics (OHDSI): opportunities for observational researchers. Stud. Health Technol. Inform. 216, 574–578 (2015).

41. Lee, D. D. & Seung, H. S. Learning the parts of objects by non-negative matrix factorization. Nature 401, 788–791 (1999).

42. Brunet, J.-P., Tamayo, P., Golub, T. R. & Mesirov, J. P. Metagenes and molecular pattern discovery using matrix factorization. Proc. Natl Acad. Sci. USA 101, 4164–4169 (2004).

43. Prentice, R. L. A case–cohort design for epidemiologic cohort studies and disease prevention trials. Biometrika 73, 1–11 (1986).

44. Horvitz, D. G. & Thompson, D. J. A generalization of sampling without replacement from a finite universe. J. Am. Stat. Assoc. 47, 663–685 (1952).

45. Hansen, J. & Gebhart, T. Sheaf neural networks. Preprint at https://arxiv.org/abs/2012.06333 (2020).

46. Bodnar, C., Di Giovanni, F., Chamberlain, B. P., Liò, P. & Bronstein, M. M. Neural sheaf diffusion: a topological perspective on heterophily and oversmoothing in GNNs. Adv. Neural Inf. Process. Syst. 35, 18527–18541 (2022).

47. Garg, S., Wu, Y., Smola, A. J., Balakrishnan, S. & Lipton, Z. C. Mixture proportion estimation and PU learning: a modern approach. Adv. Neural Inf. Process. Syst. 34 (2021).

48. Paszke, A. et al. PyTorch: an imperative style, high-performance deep learning library. Adv. Neural Inf. Process. Syst. 32, 8024–8035 (2019).

49. Harris, C. R. et al. Array programming with NumPy. Nature 585, 357–362 (2020). 10.1038/s41586-020-2649-2

50. Virtanen, P. et al. SciPy 1.0: fundamental algorithms for scientific computing in Python. Nat. Methods 17, 261–272 (2020). 10.1038/s41592-019-0686-2

51. National Center for Health Statistics. ICD-10-CM Tabular List of Diseases and Injuries, 2020 Addenda (Centers for Disease Control and Prevention, 2019); effective 1 October 2019.

52. Clopper, C. J. & Pearson, E. S. The use of confidence or fiducial limits illustrated in the case of the binomial. Biometrika 26, 404–413 (1934). 10.1093/biomet/26.4.404

